# Synchronized Return of Respiratory Virus Seasonality Across Four Climatically Distinct U.S. Military Communities, 2022–2026

**DOI:** 10.64898/2026.12.04.26369700

**Authors:** John L. MacArthur, Jamie L. Dombach, Michael Min, Kurt Jerke, Rachael Downham, Andrew Bodwell, Ryan Rodriguez, Denis Glinski, Christopher Stewart, Melanie Jones, Benjamin Konopka, Melanie Alba, Thomas Yeo, Edwin Kamau

## Abstract

The COVID-19 pandemic disrupted the seasonality of respiratory viruses, and it is unclear whether pre-pandemic patterns have returned uniformly across climates. We analyzed 319,754 molecular respiratory tests from four U.S. Army medical centers in Hawaii, Washington, Texas and North Carolina (March 2022–February 2026) and calculated monthly positivity for each pathogen among tests that reported it. Respiratory syncytial virus (RSV) positivity peaked in October 2022 at all four sites, then shifted later, reaching December by 2024–25 and December to February in 2025–26. Influenza A peaked in November 2022 and in December or January thereafter. SARS-CoV-2 peaked each summer, in July or August, at 24% to 28% positivity. Monthly positivity was correlated across all sites for SARS-CoV-2 (r = 0.63–0.94), influenza A (r = 0.61–0.86) and RSV (r = 0.69–0.92), including tropical Honolulu, but less so for rhinovirus/enterovirus (r = 0.29–0.59), which peaked each September. Influenza A peaked in the same month in all age groups in three of four seasons, whereas after 2022 RSV peaked in children aged ≤5 years 1 to 2 months before adults. Influenza A positivity was higher in colder, drier months and rhinovirus/enterovirus positivity when schools were in session; air arrivals were not associated with higher positivity. Coinfections were found in 18.2% of syndromic panels from children aged ≤5 years and varied little by season, but the viruses involved followed the seasons. Respiratory virus seasonality has returned in step across climatically distinct communities, with RSV timing still moving back toward its pre-pandemic winter peak.

**IMPORTANCE:** Laboratories and hospitals plan testing, staffing and prevention around when respiratory viruses circulate, but pandemic disruptions made that timing unreliable. Using nearly 320,000 tests from military hospitals in four different climates, we show that influenza, RSV and SARS-CoV-2 again follow regular seasons. The four communities move largely in step, including Hawaii, where seasonality has historically differed from that in the continental United States. RSV, which surged unusually early in autumn 2022, has since shifted later, approaching its pre-pandemic winter pattern, while SARS-CoV-2 has settled into recurring summer waves. These findings give laboratories and public health programs current, multi-site evidence for timing testing capacity, RSV immunization and infection-control measures, and a baseline for detecting the next disruption.

## INTRODUCTION

The COVID-19 pandemic disrupted the circulation of nearly every respiratory virus. Nonpharmaceutical interventions, such as masking and school closures, suppressed influenza and respiratory syncytial virus (RSV) in 2020–2021, and their return was marked by out-of-season and unusually early epidemics. This included an intense RSV season in autumn 2022 (1–4). The return of these viruses to stable, predictable seasons matters to laboratories (which plan testing capacity around them) and to programs that time RSV immunization and infection-control measures.

Most post-pandemic seasonality data come from national surveillance systems that aggregate many laboratories (4, 5), or from single centers in one climate (6–8). Few studies compare the same pathogens, measured the same way, across climatically distinct settings over several seasons. Tropical settings such as Hawaii are of particular interest because respiratory virus seasonality there has historically differed from that in the continental United States (9, 10). Military communities offer a useful comparison: their members are served by a single electronic health record and laboratory system and move frequently between installations. We used four years of molecular respiratory testing at four U.S. Army medical centers in Hawaii, Washington, Texas and North Carolina to describe pathogen-specific positivity over time, compare seasonal timing across sites and age groups, and test whether local weather, air travel and school terms explained variation beyond the usual seasonal pattern. The age distribution of these pathogens and the incremental yield of syndromic panels in this cohort are reported separately (11).

## RESULTS

### Cohort and overall positivity

The study included 319,754 molecular respiratory tests from 201,172 patients at Tripler (TAMC; 59,870 tests), Madigan (MAMC; 79,760), Brooke (BAMC; 104,251) and Womack (WAMC; 75,873) Army Medical Centers (11). SARS-CoV-2 single-plex assays accounted for 125,022 tests (39.1%), limited multiplex assays for 163,426 (51.1%) and syndromic panels for 31,306 (9.8%). Among tests that reported each target, positivity was 13.3% for SARS-CoV-2, 7.5% for influenza A, 1.2% for influenza B and 4.7% for RSV; among syndromic panels it was 22.9% for rhinovirus/enterovirus (RV/EV) (Table 1). Four site-months had unusually few tests of any kind (BAMC in January, May and October 2025 and WAMC in October 2025; Table S1) and were analyzed as recorded.

**TABLE 1.** Positivity by pathogen and site, March 2022–February 2026.

| **Pathogen** | **All sites, detected/tested (%)** | **TAMC (%)** | **MAMC (%)** | **BAMC (%)** | **WAMC (%)** |
|---|---|---|---|---|---|
| SARS-CoV-2 | 41,117/309,705 (13.3) | 10.5 | 16.7 | 10.9 | 15.4 |
| Influenza A | 14,522/193,830 (7.5) | 4.4 | 8.6 | 7.2 | 10.0 |
| Influenza B | 2,264/193,817 (1.2) | 0.4 | 0.8 | 1.3 | 1.7 |
| RSV | 5,555/117,546 (4.7) | 2.8 | 5.1 | 6.4 | 5.7 |
| RV/EV | 7,129/31,189 (22.9) | 26.7 | 20.0 | 21.1 | 24.7 |
| Adenovirus | 1,447/31,191 (4.6) | 6.9 | 3.9 | 2.9 | 5.6 |
| PIV 1–4 | 1,646/30,802 (5.3) | 7.2 | 4.6 | 4.1 | 5.9 |
| Seasonal coronaviruses | 1,336/30,805 (4.3) | 4.2 | 4.0 | 4.5 | 4.8 |
| Human metapneumovirus | 921/31,191 (3.0) | 3.4 | 2.8 | 2.5 | 3.6 |
| *M. pneumoniae* | 307/30,805 (1.0) | 1.3 | 0.8 | 1.0 | 0.8 |

Tested, tests that reported the target. RV/EV through *M. pneumoniae* are reported only by syndromic panels. PIV and seasonal coronavirus detections are summed across types; denominators are tests reporting PIV-1 and CoV-229E, which every panel reports. TAMC, Tripler; MAMC, Madigan; BAMC, Brooke; WAMC, Womack Army Medical Center.

### RSV returned early, then shifted toward winter

RSV activity was low in spring 2022 (peak positivity 4.3%, June 2022). It then peaked in October 2022 at all four sites (15.8% pooled), earlier than the usual pre-pandemic winter peak. The peak then moved to November 2023 (13.9%) and December 2024 (12.8%) and stayed in December in 2025 (8.1%) (Fig. 1 and 2). Site peaks fell within 1 month of each other through 2024–25 and within 2 months in 2025–26 (December 2025 to February 2026).

**FIG 1.**
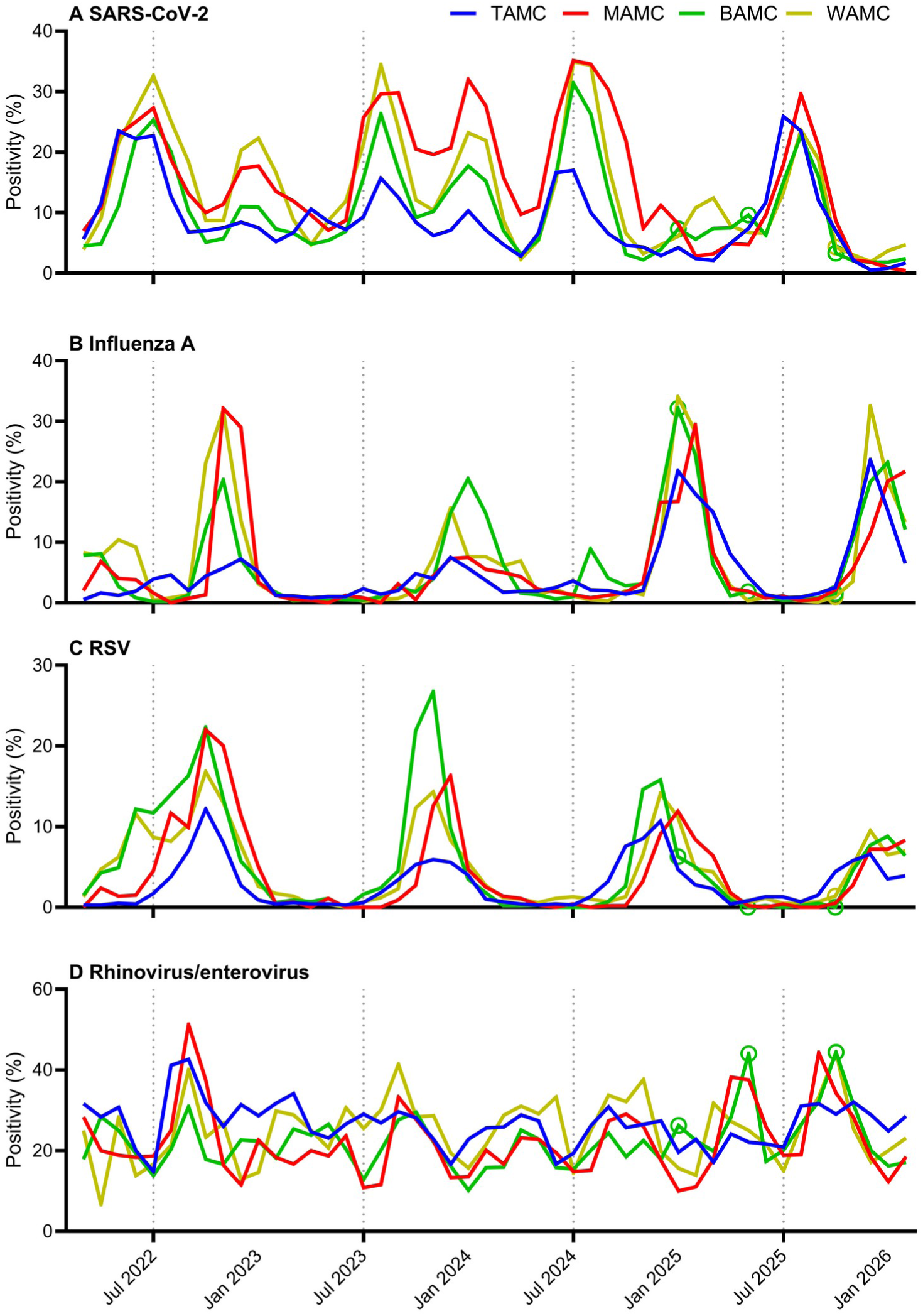
Monthly positivity of (A) SARS-CoV-2, (B) influenza A, (C) RSV and (D) rhinovirus/enterovirus at four U.S. Army medical centers, March 2022–February 2026. Positivity is the percentage of tests reporting each target in which it was detected; RV/EV is reported only by syndromic panels. One line per site: TAMC (Honolulu, HI), MAMC (Tacoma, WA), BAMC (San Antonio, TX) and WAMC (Fayetteville, NC). Open circles mark the four site-months with unusually few tests.

**FIG 2.**
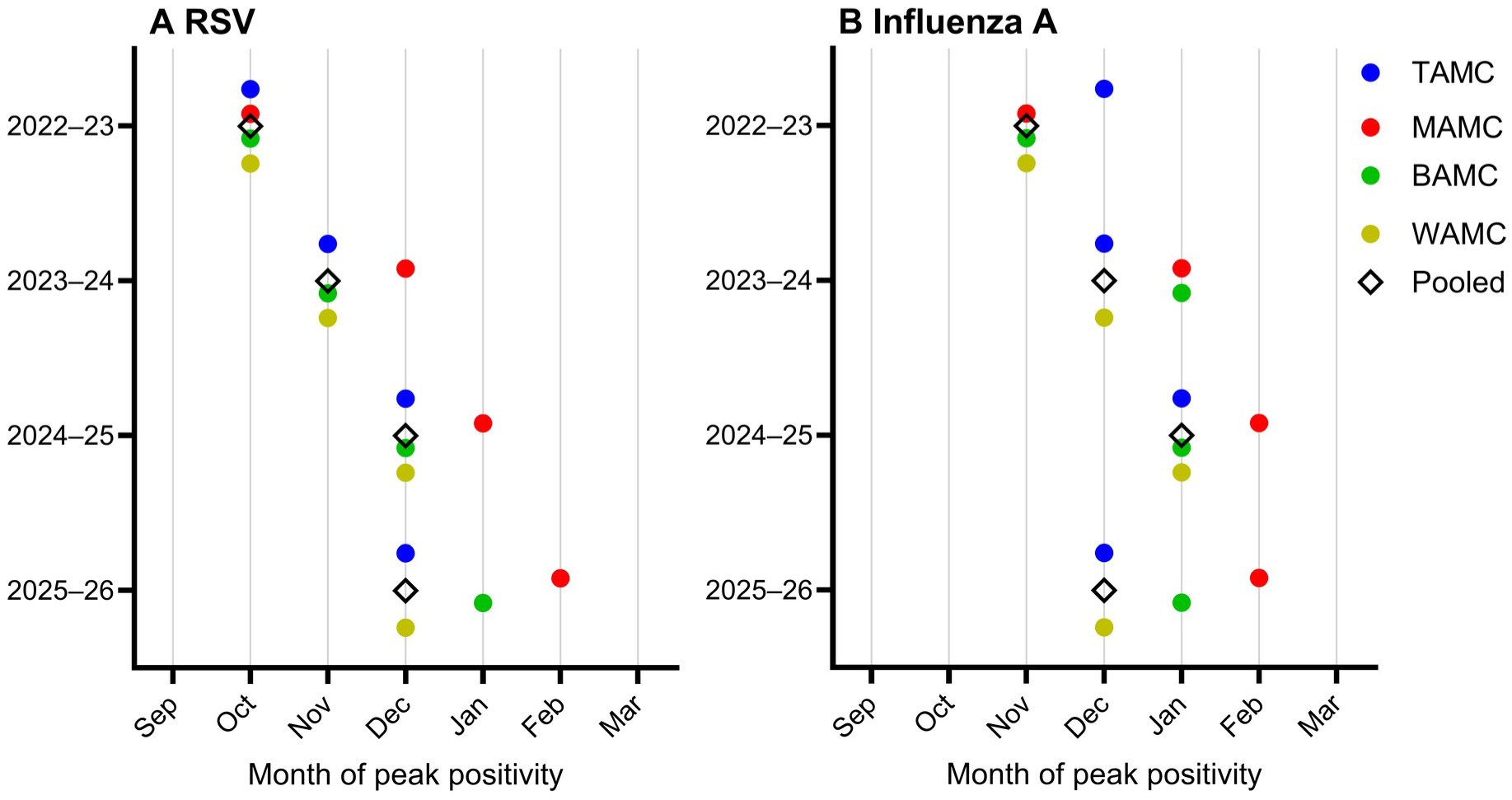
Peak month of RSV and influenza A positivity by season and site. Seasons run July to June and are shown from 2022–23, the first full season (2021–22 includes March–June 2022 only); 2025–26 ends in February 2026. Filled circles, individual sites; open diamonds, all sites pooled.

### Influenza

Influenza A had a late-spring wave in April 2022 (6.3%), then peaked in November 2022 (22.3%), December 2023 (13.2%), January 2025 (28.0%) and December 2025 (24.2%), one peak per season (Fig. 1 and 2). The four sites peaked within 1 month of each other in each season except 2025–26 (within 2 months). In 2025–26, RSV and influenza A peaked in the same month at each site: December at TAMC and WAMC, January at BAMC and February at MAMC. RSV positivity was nearly flat around its peak that season (6.6% to 9.5% at the site peaks), and at MAMC both viruses were still rising in February 2026, the last month of the study. Influenza B was uncommon except in 2023–24 (peak 5.9%, December 2023) and at the end of the study (9.8% in February 2026).

### SARS-CoV-2 settled into summer waves

Pooled SARS-CoV-2 positivity peaked each summer: July 2022 (26.8%), August 2023 (26.2%), July 2024 (27.5%) and August 2025 (24.3%) (Fig. 1). At every site, the highest positivity in each calendar year from 2022 to 2025 fell between July and September, except at TAMC in 2022 (May).

### Other viruses

Pooled RV/EV positivity among syndromic panels peaked each September (41.2% in 2022, 31.3% in 2023, 28.2% in 2024 and 33.4% in 2025). All four sites peaked in September 2022 and three of four in September 2023; in later seasons, site peaks were more scattered. Human metapneumovirus peaked between March and June at all four sites, later each year: pooled peaks were March 2023 (12.9%), April 2024 (8.7%) and May 2025 (8.5%). *M. pneumoniae* was detected in 1.0% of syndromic panels; its 2024 resurgence in this cohort is reported separately (11).

### Synchrony across sites

Monthly positivity was correlated across the four sites for SARS-CoV-2 (Pearson r = 0.63–0.94), influenza A (r = 0.61–0.86) and RSV (r = 0.69–0.92), less so for human metapneumovirus (r = 0.50–0.68) and least for RV/EV (r = 0.29–0.59) (Fig. S1). Correlations involving TAMC were the lowest for each of the first three viruses (SARS-CoV-2, 0.63–0.71; influenza A, 0.61–0.77; RSV, 0.69–0.74), but TAMC’s influenza A and RSV peaks still fell within 1 month of the continental sites in each season through 2024–25.

### Timing by age group

Influenza A peaked in the same month in all four age groups in 2022–23 (November), 2023–24 (December) and 2025–26 (December), and in January in 2024–25 in all groups except adults aged ≥65 years (February) (Fig. 3). Peak influenza A positivity was highest in children aged >5 to 18 years in every season (21.9% to 48.1%; 48.1% in November 2022). RSV peaked in October 2022 in every age group except adults aged ≥65 years (November). In each later season, RSV peaked in children aged ≤5 years 1 to 2 months before adults aged 19 to 64 and ≥65 years (November vs December 2023, December 2024 vs January 2025 and December 2025 vs February 2026, the last month of the study), and peak positivity in children aged ≤5 years (22.7% to 38.5%) was several times that in adults (4.0% to 7.1%). SARS-CoV-2 peaked in July or August in every age group in every season.

**FIG 3.**
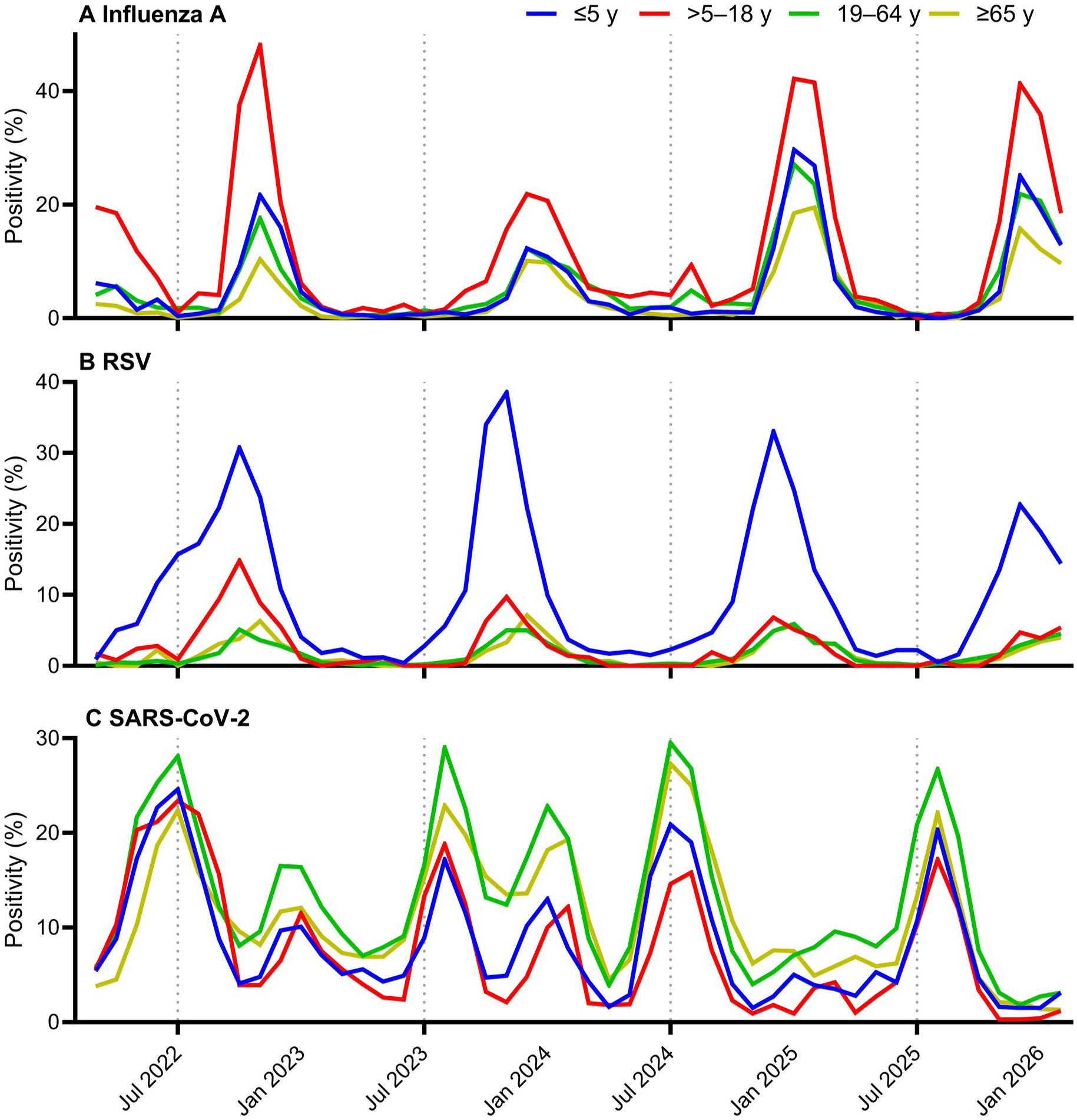
Monthly positivity by age group for (A) influenza A, (B) RSV and (C) SARS-CoV-2, all sites pooled. Age groups: ≤5 years, >5 to 18 years, 19 to 64 years and ≥65 years.

### Weather, air travel and school terms

After adjustment for site and calendar month, influenza A positivity was higher in colder and drier months (rate ratio [RR] per 5°F higher mean temperature, 0.84; 95% CI, 0.72 to 0.98; RR per 10-point higher relative humidity, 0.71; 0.52 to 0.97) and in months with school in session (RR for a full month vs none, 2.29; 1.03 to 5.13) (Fig. 4). The school-term estimate for influenza A was not robust: it was smaller and imprecise when March to August 2022 was excluded (1.42; 0.52 to 3.86), when season-year effects were added (1.99; 0.86 to 4.61) and in children aged ≤18 years (2.13; 0.76 to 5.99) (Table S2). RV/EV positivity was higher with school in session (1.59; 1.18 to 2.13), as it was in children aged ≤18 years (1.47; 1.18 to 1.83) and in every sensitivity analysis (Table S2), and it rose slightly with temperature (1.05 per 5°F; 1.01 to 1.10). Compared with July, RV/EV positivity rose in August at TAMC, BAMC, and WAMC (RR, 1.37 to 1.52), where schools opened earlier in August, but not at MAMC (1.09; 0.91 to 1.30), where schools opened in the last week of August. MAMC instead had the largest September increase (2.34; 1.97 to 2.79) (Fig. S3; Table S3). Coinfection was more common in colder months (0.88 per 5°F; 0.83 to 0.93), including among syndromic panels from children aged ≤5 years (0.93; 0.89 to 0.98). Months with more passenger arrivals did not have higher positivity for SARS-CoV-2 (1.02 per 10% more arrivals; 0.89 to 1.18), influenza A (0.90; 0.74 to 1.09) or RV/EV (1.01; 0.97 to 1.06), and RSV positivity was lower (0.64; 0.45 to 0.92); coinfection was slightly more common (1.09; 1.02 to 1.17), but not after season-year effects were added (1.03; 0.96 to 1.12). SARS-CoV-2 positivity was not associated with temperature or school terms; positive associations with humidity and wind speed were not present after season-year effects were added (Table S2).

**FIG 4.**
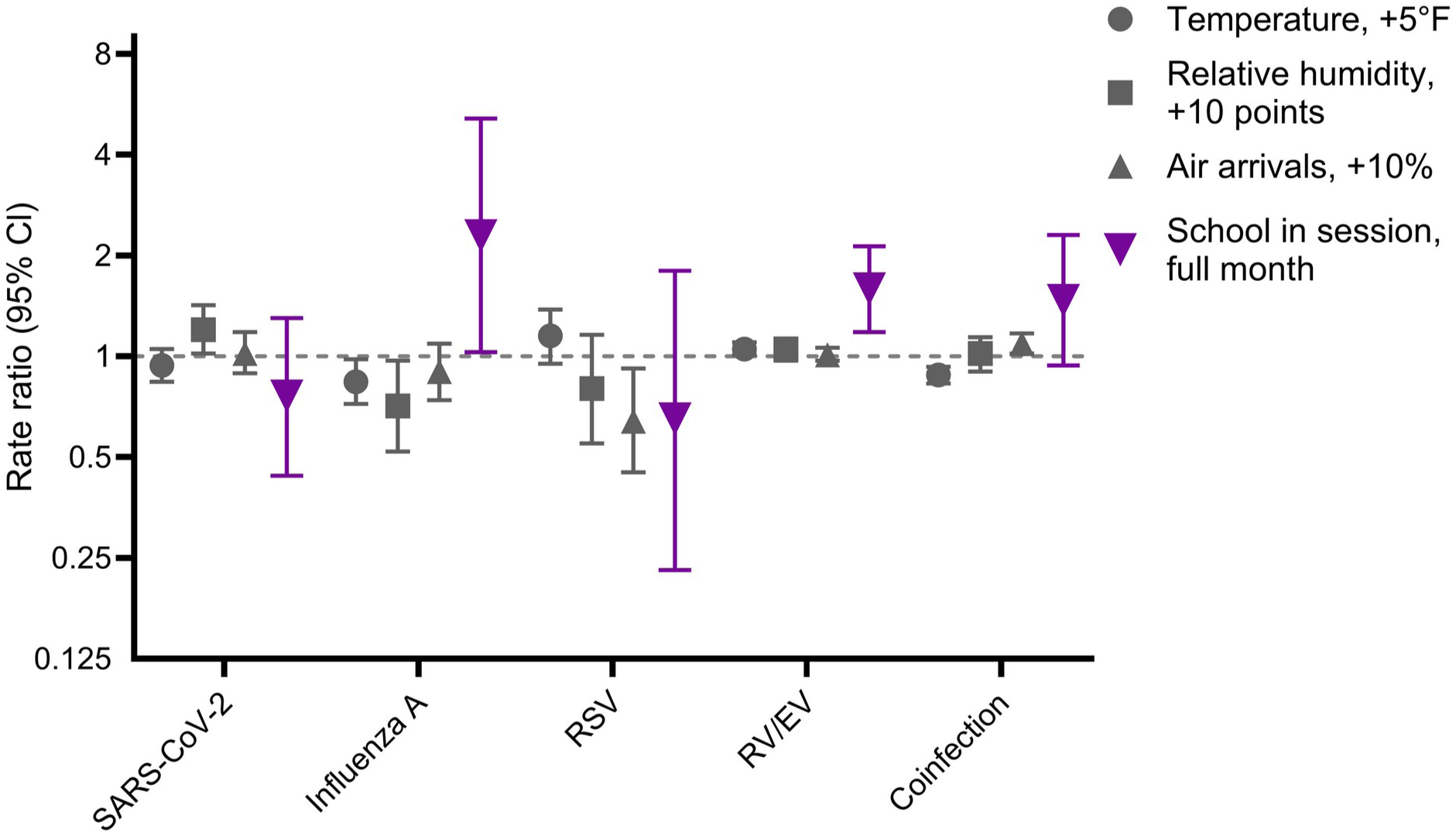
Weather, air travel, school terms and respiratory virus positivity. Rate ratios (95% CIs) from negative binomial models of monthly detections, with the log number of tests as an offset and site and calendar-month fixed effects, for SARS-CoV-2, influenza A, RSV, RV/EV and coinfection, per 5°F higher mean temperature, 10 points higher relative humidity, 10% more domestic passenger arrivals and a full month vs no month of school in session. Models also included precipitation and maximum wind speed (Table S2). Rate ratios below 1 indicate lower positivity. Error bars that do not cross the dashed line at 1 indicate P < 0.05; exact P values are given in Table S2.

### Coinfections

Coinfections were concentrated in young children (11). Among syndromic panels from children aged ≤5 years, 2,042 of 11,239 (18.2%) detected two or more organisms, with similar proportions at each site (15.1% to 19.4%) and in each season (16.9% to 19.5%). The proportion changed little through the year (17.7% to 20.9% in each calendar month from October to June) and was lowest from July to September (14.6% vs 19.1% in other months, P < 0.001) (Fig. S2A). It correlated only weakly with RSV (r = 0.24) and influenza A (r = 0.11) positivity in the same children. Instead, the viruses involved changed with the season: RSV was present in 41% to 49% of coinfections from October to December and influenza A in 28% to 33% in December and January, whereas RV/EV was present in 64% to 81% and adenovirus in 38% to 46% from March to September, and human metapneumovirus in 18% to 21% from March to May (Fig. S2B). Across all ages and sites, RV/EV was present in 1,809 of 2,911 coinfections (62.1%); the most common combinations were adenovirus with RV/EV (469), RSV with RV/EV (281) and influenza A with SARS-CoV-2 (221), and 195 of these 221 were detected by limited multiplex assays (Fig. S2C).

## DISCUSSION

Across four years and four climatically distinct military communities, respiratory virus seasonality re-established in step. From 2022–23 onward, the four sites’ influenza A peaks fell within 1 to 2 months of one another in every season, as did their RSV peaks; SARS-CoV-2 settled into recurring summer waves; and monthly positivity for these viruses was correlated across all sites (r = 0.61–0.94), including tropical Honolulu. RSV, which returned in an unusually early October peak in 2022, shifted later and by 2024–25 again peaked in December, its pre-pandemic winter timing.

The early RSV season in autumn 2022 and its progressive return toward December and January match national reports of post-pandemic RSV seasons that began early after two years of suppressed transmission (3, 4). Our data extend those reports by showing the same shift, in the same months, in Hawaii, Washington, Texas and North Carolina. In each season after 2022, RSV peaked in children aged ≤5 years 1 to 2 months before adults, consistent with young children leading community RSV transmission. RSV prevention changed during this period, with nirsevimab (a long-acting monoclonal antibody for infants) and maternal and older-adult RSV vaccines introduced from the 2023–24 season (12–14); these may have contributed to lower peak positivity in later seasons, but our data cannot separate their effect from returning seasonal patterns.

The synchrony of Honolulu with the continental sites is notable, because respiratory virus seasonality in Hawaii has historically differed from that in the continental United States (9, 10). Correlations involving TAMC were the lowest for SARS-CoV-2, influenza A and RSV, but its peaks still fell within 1 month of the other sites through 2024–25. Military communities move frequently between installations, and Hawaii is closely linked by air travel to the continental United States; however, after adjustment for site and calendar month, months with more passenger arrivals did not have higher positivity for any virus, so we found no evidence that month-to-month changes in travel volume explain the synchrony we observed. RSV positivity was lower in months with more arrivals, including after season-year effects were added (Table S2); we do not interpret this as protective, because the models cannot fully separate travel volume from the shift in RSV timing across seasons, and it may have arisen by chance. Colder months had higher influenza A positivity, as, less consistently, did the drier months, but these associations describe departures from each month’s usual level rather than the shared timing of the seasons.

Pooled SARS-CoV-2 positivity peaked every July or August, consistent with the late-summer waves reported nationally since 2022 (15), and the timing was the same at all four sites and in every age group. RV/EV peaked each September, consistent with the return of children to school (16, 17). The rise in RV/EV followed local school openings. It began in August at the three sites whose schools opened earlier in August but not until September at MAMC, where schools opened last. Influenza A positivity was highest in school-age children in every season as school terms are known to shape influenza transmission (18). In our models, positivity in months with school in session was about 1.6 times higher for RV/EV than in months without school. The corresponding influenza A estimate (about 2.3 times higher) was imprecise and not robust; it was smaller and not statistically significant when the early 2022 months were excluded, when season-year effects were added and in children. Human metapneumovirus peaked in spring, occurring a little later each year. In children aged ≤5 years, coinfection was detected in a nearly constant proportion of syndromic panels through the year, falling only in late summer. The viruses involved followed the seasons: RSV and influenza A in winter, and RV/EV, adenovirus and human metapneumovirus in spring and summer. This pattern suggests that coinfection mainly reflects the year-round circulation of RV/EV and adenovirus in young children, onto which the seasonal viruses are added (17).

For laboratories, these patterns support planning testing capacity, reagent supply and staffing around a summer SARS-CoV-2 wave and a winter influenza and RSV season, and they indicate that recent RSV seasons have been arriving later than the 2022 season suggested. The choice of which assay to use for which patient in this cohort is addressed separately (11).

This study has limitations. Positivity reflects who was tested and with which assay, so it captures clinically ascertained infections rather than community incidence, and changes in testing practice over time, including the shift from single-plex to multiplex assays, may have affected it; we reduced this by calculating positivity only among tests that reported each target. Repeat tests in the same patient were counted individually, but few positive results (1.6% for influenza A to 3.6% for SARS-CoV-2) followed a positive result for the same virus in the same patient within the previous 30 days, so repeat testing of persistent shedders is unlikely to have changed monthly positivity. Four site-months had unusually low testing volume, and the 2025–26 season was incomplete at the end of the study. Data come from one health system serving a military population, which may limit generalizability. The weather, air-travel and school-term analysis was ecological, used monthly values for each site, assigned school calendars at the district level, with some district-years extrapolated from current calendars, and used commercial passenger arrivals at the nearest airport, which do not capture military flights or travel through other airports. Because arrivals varied almost entirely between sites, the models had little month-to-month variation in travel with which to detect an association. With five outcomes and six predictors, some associations may have arisen by chance.

## MATERIALS AND METHODS

### Study design and setting

We conducted a retrospective, multicenter study of molecular respiratory tests performed for routine clinical care at four U.S. Army medical centers: Tripler Army Medical Center (TAMC; Honolulu, HI), Madigan Army Medical Center (MAMC; Tacoma, WA), Brooke Army Medical Center (BAMC; San Antonio, TX) and Womack Army Medical Center (WAMC; Fayetteville, NC). The centers serve active-duty service members, retirees and their families. The study period was March 1, 2022, through February 28, 2026, beginning after the Omicron BA.1 wave. Result-level records were extracted from the Military Health System electronic health record (MHS GENESIS) and de-identified before analysis. The cohort was described previously (11).

### Assays and definitions

Tests were grouped into three tiers by the targets reported: SARS-CoV-2 single-plex assays; limited multiplex assays reporting two to four of SARS-CoV-2, influenza A, influenza B and RSV; and a syndromic respiratory panel reporting 22 targets. All assays were FDA-cleared or authorized; manufacturer and platform were not available in the extract, so assays were classified by the targets reported. A test was defined as all results for the same patient reported at the same minute, and repeat tests in the same patient were counted separately. A detection was one organism reported in one test, with influenza A subtypes counted as influenza A. Age groups, based on age in completed years at testing, were ≤6 months, >6 months to 5 years, >5 to 18 years, 19 to 64 years and ≥65 years; for age-specific timing, the two youngest groups were combined (≤5 years) because monthly counts in infants were small.

### Positivity and seasonal timing

Monthly tests and detections were tabulated by site, assay tier, age group and pathogen. Positivity for each pathogen was the percentage of tests reporting that target in which it was detected, so that changes in the mix of assays over time did not change the denominator. Monthly totals agreed with the full cohort to within 0.4% (318,516 of 319,754 tests; 76,351 detections). Seasons ran from July to June. The peak month of each season was the month with the highest positivity, determined for all sites pooled, for each site separately and for each age group. Four site-months with unusually few tests (BAMC in January, May and October 2025; WAMC in October 2025) were analyzed as recorded.

### Statistical analysis

Agreement in timing across sites was measured with Pearson correlation coefficients between each pair of sites’ monthly positivity, for each pathogen. Coinfection was defined as detection of two or more different organisms in one test, with influenza A subtypes counted once; because single-plex assays detect one organism, coinfection was analyzed among multiplex tests. Seasonal patterns were examined among syndromic panels in children aged ≤5 years (in whom most coinfections occurred) so that changes in the age mix of tested patients did not affect comparisons between months. Monthly proportions were compared with the positivity of each virus in the same group using Pearson correlation, and the proportion in July to September was compared with the rest of the year by χ^2^ test. Analyses used Python 3.13.11 (pandas 3.0.5 and SciPy 1.18.1) and Microsoft Excel Power Query, and figures were prepared in Matplotlib 3.11.2 and GraphPad Prism 11.1.0 (GraphPad Software).

### Weather, air travel and school terms

Daily mean temperature, mean relative humidity, total precipitation and maximum wind speed at each hospital’s coordinates were obtained from the Open-Meteo historical weather archive (https://open-meteo.com; accessed 27 November 2026) and averaged (precipitation summed) by month. Monthly passengers arriving on domestic flights at Honolulu (HNL), Seattle–Tacoma (SEA), San Antonio (SAT) and Fayetteville (FAY) airports were obtained from the Bureau of Transportation Statistics T-100 Domestic Segment data for U.S. carriers (https://www.transtats.bts.gov; accessed 27 November 2026). For each site and month, the proportion of weekdays on which schools serving the installation were in session was calculated for the Hawaii State Department of Education, Clover Park School District, Fort Sam Houston Independent School District and, for Fort Bragg, the mean of Department of Defense Education Activity schools and Cumberland County Schools. Published first and last days of instruction and Thanksgiving, winter, spring, and fall breaks were used, with standard single-day holidays added by rule. Complete published calendars were used where available, and district-years without a historical calendar (Department of Defense Education Activity schools in 2021– 22 and Cumberland County Schools in 2021–22, 2022–23 apart from the first day and 2024–25) were extrapolated from each district’s 2026–27 calendar. For each of SARS-CoV-2, influenza A, RSV and RV/EV, monthly detections were modeled with negative binomial (NB2) regression, with dispersion estimated by profile likelihood, using the log number of tests reporting that target as an offset, with all six predictors and site and calendar-month fixed effects, so that associations reflect departures from each site’s average level and calendar-month pattern common to all sites; for school terms, they reflect differences in school timing between sites in the same calendar month. Coinfections among all multiplex tests were modeled in the same way, with the percentages of tests that were syndromic panels and that were from children aged ≤5 years as additional covariates. Rate ratios are reported per 5°F higher temperature, 10 percentage points higher relative humidity, 1 inch more precipitation, 5 mph higher maximum wind, 10% more arriving passengers and a full month vs no month of school in session. Standard errors were heteroskedasticity and autocorrelation consistent (panel Newey–West, lag of 3 months), and P values were not adjusted for multiple comparisons. Sensitivity analyses excluded the four low-volume site-months, excluded March to August 2022, added respiratory season-year (July to June) fixed effects, repeated the models in children aged ≤18 years and modeled coinfection among syndromic panels from children aged ≤5 years. Models were fitted with statsmodels 0.15.0 in Python 3.13.11; the analysis code is available at https://github.com/dg0134/respiratory_seasonality_models/. In an exploratory analysis, RV/EV positivity in August, September and October was compared with July at each site, pooling the study years, using negative binomial models with log tests as an offset and year fixed effects, with heteroskedasticity-robust standard errors (Fig. S3).

## Ethics

Data were obtained under protocols approved by the Tripler Army Medical Center Institutional Review Board, and all analyses used de-identified data.

## Data availability

Monthly aggregate counts underlying the tables and figures are provided in the supplemental material (Table S1). Additional data are available from the corresponding author on reasonable request, subject to Defense Health Agency data-release requirements.

Analysis code and the school-calendar dates used are available at https://github.com/dg0134/respiratory_seasonality_models/.

## ACKNOWLEDGMENTS

We thank the laboratory staff at Tripler, Madigan, Brooke and Womack Army Medical Centers.

## Author contributions

Conceptualization, J.L.M., J.L.D. and E.K.; data curation, J.L.M., J.L.D., M.M., T.Y., E.K., D.G. and C.S.; formal analysis, J.L.M., E.K., D.G. and C.S.; software, D.G.; validation, C.S.; resources (IRB protocol and data access), J.L.D. and M.M.; visualization, J.L.M. and D.G.; writing—original draft, J.L.M. and J.L.D.; writing—review and editing, all authors.

## Disclaimer

The views expressed in this article are those of the authors and do not necessarily reflect the official policy or position of the Department of the Army, the Defense Health Agency, the Department of Defense or the U.S. Government.

## Use of AI tools

Microsoft Copilot assisted with initial language editing. Claude (Anthropic) assisted with data verification, statistical analysis, literature searches and drafting of the manuscript text. The authors reviewed and verified all AI-assisted content and take full responsibility for the manuscript.

## FIGURE AND SUPPLEMENTAL LEGENDS

**FIG S1.** Pearson correlation of monthly positivity between each pair of sites for SARS-CoV-2, influenza A, RSV, RV/EV and human metapneumovirus, March 2022–February 2026. All panels share one color scale; diagonal cells (each site with itself) are blank.

**FIG S2.** Coinfections. (A) Monthly percentage of syndromic panels from children aged ≤5 years with two or more organisms detected, all sites pooled. (B) Percentage of coinfections that included RSV, influenza A, SARS-CoV-2, RV/EV, adenovirus or human metapneumovirus, by calendar month (all ages and sites). (C) The 10 most common combinations, by assay.

**FIG S3.** RV/EV positivity after the start of the school year, by site. Rate ratios (95% CIs) for August, September and October relative to July, with the four study years pooled, from negative binomial models with log tests as an offset and year fixed effects, with heteroskedasticity-robust standard errors. Open diamonds, all sites pooled. Legend dates give the range of first days of instruction across school years (Table S3).

**TABLE S1.** Monthly tests by site and assay tier, March 2022–February 2026. Site-months with unusually low volume are marked.

**TABLE S2.** Rate ratios (95% CIs) for temperature, relative humidity, precipitation, maximum wind speed, domestic passenger arrivals and school terms from all models and sensitivity analyses.

**TABLE S3.** First day of instruction by school district and school year. All calendar dates used, their sources and the rules used to extrapolate district-years without a published calendar are available at https://github.com/dg0134/respiratory_seasonality_models/.

