## Supplemental Tables S1-S3 and Figures S1-S3 for "Synchronized Return of Respiratory Virus Seasonality Across Four Climatically Distinct U.S. Military Communities, 2022–2026"

**TABLE S1** Monthly molecular respiratory tests by site and assay tier, March 2022–February 2026

| Month | TAMC | MAMC | BAMC | WAMC | All sites | SARS-CoV-2 single-plex | Limited multiplex | Syndromic panel |
|---|---|---|---|---|---|---|---|---|
| Mar 2022 | 2,677 | 3,437 | 4,154 | 784 | 11,052 | 7,535 | 3,279 | 238 |
| Apr 2022 | 2,309 | 4,935 | 3,976 | 1,962 | 13,182 | 9,428 | 3,453 | 301 |
| May 2022 | 3,365 | 7,410 | 4,261 | 2,773 | 17,809 | 13,027 | 4,406 | 376 |
| Jun 2022 | 2,783 | 6,648 | 4,930 | 2,410 | 16,771 | 12,087 | 4,329 | 355 |
| Jul 2022 | 2,573 | 5,484 | 4,914 | 2,635 | 15,606 | 11,176 | 4,137 | 293 |
| Aug 2022 | 2,511 | 4,923 | 4,716 | 2,457 | 14,607 | 9,925 | 4,295 | 387 |
| Sep 2022 | 2,010 | 3,258 | 4,158 | 2,440 | 11,866 | 7,225 | 4,165 | 476 |
| Oct 2022 | 1,912 | 3,602 | 4,651 | 2,799 | 12,964 | 6,723 | 5,637 | 604 |
| Nov 2022 | 1,690 | 4,256 | 4,870 | 3,219 | 14,035 | 6,178 | 7,116 | 741 |
| Dec 2022 | 1,511 | 2,852 | 4,568 | 2,735 | 11,666 | 4,848 | 6,240 | 578 |
| Jan 2023 | 1,683 | 3,763 | 4,588 | 2,998 | 13,032 | 6,551 | 5,965 | 516 |
| Feb 2023 | 1,442 | 3,163 | 3,502 | 2,486 | 10,593 | 5,307 | 4,793 | 493 |
| Mar 2023 | 1,549 | 2,070 | 3,479 | 2,284 | 9,382 | 4,092 | 4,729 | 561 |
| Apr 2023 | 1,298 | 1,145 | 3,001 | 1,511 | 6,955 | 2,672 | 3,792 | 491 |
| May 2023 | 1,247 | 1,177 | 2,284 | 984 | 5,692 | 2,064 | 3,125 | 503 |
| Jun 2023 | 1,087 | 708 | 905 | 602 | 3,302 | 1,050 | 1,791 | 461 |
| Jul 2023 | 1,072 | 350 | 819 | 616 | 2,857 | 751 | 1,680 | 426 |
| Aug 2023 | 1,264 | 610 | 1,516 | 1,429 | 4,819 | 1,571 | 2,752 | 496 |
| Sep 2023 | 1,255 | 759 | 1,699 | 2,038 | 5,751 | 1,707 | 3,441 | 603 |
| Oct 2023 | 1,301 | 819 | 1,396 | 1,769 | 5,285 | 1,135 | 3,523 | 627 |
| Nov 2023 | 1,248 | 771 | 1,633 | 2,016 | 5,668 | 726 | 4,164 | 778 |
| Dec 2023 | 1,099 | 810 | 1,914 | 2,436 | 6,259 | 724 | 4,672 | 863 |
| Jan 2024 | 1,490 | 1,078 | 2,081 | 2,438 | 7,087 | 978 | 5,210 | 899 |
| Feb 2024 | 1,296 | 876 | 1,788 | 2,113 | 6,073 | 774 | 4,495 | 804 |
| Mar 2024 | 1,270 | 700 | 1,160 | 1,272 | 4,402 | 462 | 3,156 | 784 |
| Apr 2024 | 1,185 | 563 | 1,021 | 1,044 | 3,813 | 373 | 2,703 | 737 |
| May 2024 | 1,232 | 498 | 715 | 752 | 3,197 | 396 | 2,079 | 722 |
| Jun 2024 | 1,267 | 508 | 701 | 573 | 3,049 | 427 | 1,946 | 676 |
| Jul 2024 | 1,307 | 604 | 1,108 | 869 | 3,888 | 607 | 2,586 | 695 |
| Aug 2024 | 1,173 | 493 | 1,390 | 1,304 | 4,360 | 765 | 2,966 | 629 |
| Sep 2024 | 1,039 | 522 | 1,165 | 1,264 | 3,990 | 587 | 2,689 | 714 |
| Oct 2024 | 496 | 584 | 1,017 | 1,105 | 3,202 | 244 | 2,161 | 797 |
| Nov 2024 | 445 | 558 | 1,024 | 987 | 3,014 | 151 | 1,966 | 897 |
| Dec 2024 | 450 | 801 | 1,525 | 1,355 | 4,131 | 146 | 2,739 | 1,246 |
| Jan 2025 | 617 | 967 | 440* | 2,053 | 4,077 | 135 | 3,022 | 920 |
| Feb 2025 | 587 | 1,054 | 1,915 | 1,597 | 5,153 | 127 | 4,160 | 866 |
| Mar 2025 | 562 | 653 | 1,373 | 1,176 | 3,764 | 113 | 2,891 | 760 |
| Apr 2025 | 483 | 540 | 1,205 | 740 | 2,968 | 98 | 2,146 | 724 |
| May 2025 | 544 | 540 | 167* | 631 | 1,882 | 87 | 1,429 | 366 |
| Jun 2025 | 411 | 315 | 893 | 485 | 2,104 | 152 | 1,376 | 576 |
| Jul 2025 | 429 | 343 | 793 | 531 | 2,096 | 172 | 1,410 | 514 |
| Aug 2025 | 493 | 550 | 1,317 | 800 | 3,160 | 336 | 2,212 | 612 |
| Sep 2025 | 532 | 629 | 1,368 | 987 | 3,516 | 474 | 2,425 | 617 |
| Oct 2025 | 502 | 560 | 271* | 301* | 1,634 | 253 | 1,146 | 235 |
| Nov 2025 | 517 | 412 | 1,263 | 880 | 3,072 | 102 | 2,218 | 752 |
| Dec 2025 | 741 | 586 | 1,942 | 1,961 | 5,230 | 71 | 3,924 | 1,235 |
| Jan 2026 | 778 | 901 | 2,314 | 1,821 | 5,814 | 58 | 4,466 | 1,290 |
| Feb 2026 | 542 | 737 | 2,143 | 1,265 | 4,687 | 56 | 3,668 | 963 |
| **Total** | **59,274** | **79,522** | **104,033** | **75,687** | **318,516** | **124,646** | **162,673** | **31,197** |

*Site-months with unusually few tests (BAMC, January, May and October 2025; WAMC, October 2025), analyzed as recorded. Monthly totals (318,516 tests) are within 0.4% of the full cohort (319,754) described in the JCM manuscript. TAMC, Tripler; MAMC, Madigan; BAMC, Brooke; WAMC, Womack Army Medical Center.

### TABLE S2. Rate ratios (95% CIs) for temperature, relative humidity, precipitation, maximum wind speed, domestic passenger arrivals and school terms from the primary models and sensitivity analyses

| Outcome | Temperature<br>(per 5°F) | Relative humidity<br>(per 10 points) | Precipitation<br>(per 1 inch) | Maximum wind<br>(per 5 mph) | Air arrivals<br>(per 10% more) | School in session<br>(full vs none) | Panel share<br>(per 10 points) | Age ≤5 share<br>(per 10 points) |
|---|---|---|---|---|---|---|---|---|
| **Primary models** | | | | | | | | |
| SARS-CoV-2<br>(N = 192) | 0.94 (0.84–1.05)<br>P = 0.257 | 1.20 (1.02–1.42)<br>P = 0.033 | 0.98 (0.93–1.04)<br>P = 0.478 | 1.94 (1.38–2.73)<br>P < 0.001 | 1.02 (0.89–1.18)<br>P = 0.759 | 0.76 (0.44–1.30)<br>P = 0.311 | — | — |
| Influenza A<br>(N = 192) | 0.84 (0.72–0.98)<br>P = 0.024 | 0.71 (0.52–0.97)<br>P = 0.031 | 1.00 (0.91–1.11)<br>P = 0.945 | 0.81 (0.45–1.46)<br>P = 0.484 | 0.90 (0.74–1.09)<br>P = 0.287 | 2.29 (1.03–5.13)<br>P = 0.043 | — | — |
| RSV<br>(N = 192) | 1.15 (0.95–1.38)<br>P = 0.147 | 0.80 (0.55–1.16)<br>P = 0.243 | 1.01 (0.92–1.12)<br>P = 0.787 | 1.13 (0.55–2.31)<br>P = 0.736 | 0.64 (0.45–0.92)<br>P = 0.015 | 0.65 (0.23–1.80)<br>P = 0.404 | — | — |
| RV/EV<br>(N = 192) | 1.05 (1.01–1.10)<br>P = 0.020 | 1.05 (0.97–1.13)<br>P = 0.221 | 0.99 (0.97–1.02)<br>P = 0.523 | 0.96 (0.84–1.11)<br>P = 0.616 | 1.01 (0.97–1.06)<br>P = 0.529 | 1.59 (1.18–2.13)<br>P = 0.002 | — | — |
| Coinfection<br>(N = 192) | 0.88 (0.83–0.93)<br>P < 0.001 | 1.02 (0.90–1.14)<br>P = 0.788 | 1.03 (1.00–1.07)<br>P = 0.043 | 0.89 (0.70–1.14)<br>P = 0.356 | 1.09 (1.02–1.17)<br>P = 0.016 | 1.47 (0.94–2.30)<br>P = 0.092 | 1.36 (1.28–1.45)<br>P < 0.001 | 1.25 (1.12–1.39)<br>P < 0.001 |
| **Excluding four low-volume site-months** | | | | | | | | |
| SARS-CoV-2<br>(N = 188) | 0.94 (0.84–1.05)<br>P = 0.270 | 1.21 (1.02–1.44)<br>P = 0.032 | 0.98 (0.92–1.04)<br>P = 0.429 | 1.96 (1.38–2.77)<br>P < 0.001 | 1.02 (0.88–1.18)<br>P = 0.777 | 0.78 (0.45–1.35)<br>P = 0.375 | — | — |
| Influenza A<br>(N = 188) | 0.84 (0.72–0.98)<br>P = 0.029 | 0.70 (0.51–0.96)<br>P = 0.029 | 1.01 (0.91–1.12)<br>P = 0.857 | 0.80 (0.44–1.46)<br>P = 0.465 | 0.90 (0.74–1.10)<br>P = 0.297 | 2.40 (1.07–5.38)<br>P = 0.034 | — | — |
| RSV<br>(N = 188) | 1.14 (0.95–1.38)<br>P = 0.161 | 0.77 (0.53–1.12)<br>P = 0.173 | 1.03 (0.93–1.13)<br>P = 0.591 | 1.05 (0.52–2.13)<br>P = 0.887 | 0.64 (0.45–0.91)<br>P = 0.012 | 0.65 (0.23–1.83)<br>P = 0.416 | — | — |
| RV/EV<br>(N = 188) | 1.05 (1.01–1.10)<br>P = 0.011 | 1.07 (0.99–1.15)<br>P = 0.086 | 0.99 (0.96–1.01)<br>P = 0.267 | 0.98 (0.86–1.13)<br>P = 0.806 | 1.01 (0.97–1.06)<br>P = 0.567 | 1.60 (1.19–2.15)<br>P = 0.002 | — | — |
| Coinfection<br>(N = 188) | 0.88 (0.83–0.93)<br>P < 0.001 | 1.03 (0.91–1.16)<br>P = 0.651 | 1.03 (1.00–1.06)<br>P = 0.069 | 0.90 (0.71–1.15)<br>P = 0.412 | 1.09 (1.02–1.17)<br>P = 0.017 | 1.49 (0.95–2.35)<br>P = 0.081 | 1.37 (1.28–1.46)<br>P < 0.001 | 1.25 (1.11–1.40)<br>P < 0.001 |
| **Excluding March to August 2022** | | | | | | | | |
| SARS-CoV-2<br>(N = 168) | 0.92 (0.82–1.03)<br>P = 0.150 | 1.19 (0.99–1.43)<br>P = 0.062 | 1.00 (0.94–1.06)<br>P = 0.877 | 1.85 (1.24–2.74)<br>P = 0.002 | 1.07 (0.91–1.25)<br>P = 0.414 | 0.85 (0.48–1.49)<br>P = 0.568 | — | — |
| Influenza A<br>(N = 168) | 0.78 (0.66–0.91)<br>P = 0.002 | 0.75 (0.54–1.05)<br>P = 0.092 | 1.02 (0.91–1.14)<br>P = 0.787 | 0.56 (0.28–1.11)<br>P = 0.095 | 0.88 (0.70–1.11)<br>P = 0.277 | 1.42 (0.52–3.86)<br>P = 0.498 | — | — |
| RSV<br>(N = 168) | 0.89 (0.78–1.02)<br>P = 0.084 | 0.74 (0.55–1.00)<br>P = 0.051 | 1.07 (0.99–1.15)<br>P = 0.087 | 0.64 (0.34–1.18)<br>P = 0.148 | 0.76 (0.58–1.00)<br>P = 0.046 | 2.18 (0.76–6.24)<br>P = 0.148 | — | — |
| RV/EV<br>(N = 168) | 1.05 (1.01–1.10)<br>P = 0.026 | 1.04 (0.96–1.12)<br>P = 0.324 | 0.99 (0.97–1.02)<br>P = 0.690 | 0.98 (0.83–1.14)<br>P = 0.761 | 1.02 (0.97–1.07)<br>P = 0.411 | 1.55 (1.15–2.08)<br>P = 0.004 | — | — |
| Coinfection<br>(N = 168) | 0.90 (0.85–0.95)<br>P < 0.001 | 1.01 (0.90–1.14)<br>P = 0.823 | 1.03 (0.99–1.06)<br>P = 0.157 | 0.95 (0.72–1.26)<br>P = 0.720 | 1.06 (0.97–1.15)<br>P = 0.197 | 1.24 (0.72–2.14)<br>P = 0.445 | 1.34 (1.25–1.44)<br>P < 0.001 | 1.32 (1.17–1.49)<br>P < 0.001 |
| **Adding respiratory season-year (July–June) fixed effects** | | | | | | | | |
| SARS-CoV-2<br>(N = 192) | 0.91 (0.82–1.00)<br>P = 0.056 | 1.05 (0.87–1.26)<br>P = 0.617 | 1.02 (0.97–1.07)<br>P = 0.481 | 1.06 (0.75–1.52)<br>P = 0.730 | 1.03 (0.91–1.17)<br>P = 0.591 | 0.95 (0.55–1.63)<br>P = 0.853 | — | — |

| Outcome | Temperature<br>(per 5°F) | Relative humidity<br>(per 10 points) | Precipitation<br>(per 1 inch) | Maximum wind<br>(per 5 mph) | Air arrivals<br>(per 10% more) | School in session<br>(full vs none) | Panel share<br>(per 10 points) | Age ≤5 share<br>(per 10 points) |
| --- | --- | --- | --- | --- | --- | --- | --- | --- |
| Influenza A<br>(N = 192) | 0.80 (0.69–0.92)<br>P = 0.003 | 0.78 (0.56–1.09)<br>P = 0.151 | 1.01 (0.91–1.12)<br>P = 0.888 | 0.73 (0.41–1.33)<br>P = 0.308 | 0.93 (0.74–1.16)<br>P = 0.507 | 1.99 (0.86–4.61)<br>P = 0.110 | — | — |
| RSV<br>(N = 192) | 1.05 (0.90–1.24)<br>P = 0.527 | 0.73 (0.52–1.04)<br>P = 0.084 | 1.06 (0.97–1.17)<br>P = 0.181 | 0.63 (0.31–1.27)<br>P = 0.194 | 0.69 (0.51–0.95)<br>P = 0.023 | 0.78 (0.27–2.21)<br>P = 0.635 | — | — |
| RV/EV<br>(N = 192) | 1.05 (1.01–1.09)<br>P = 0.018 | 1.05 (0.98–1.13)<br>P = 0.163 | 0.99 (0.97–1.02)<br>P = 0.550 | 1.00 (0.89–1.13)<br>P = 0.982 | 1.05 (1.01–1.11)<br>P = 0.027 | 1.61 (1.23–2.10)<br>P < 0.001 | — | — |
| Coinfection<br>(N = 192) | 0.89 (0.84–0.94)<br>P < 0.001 | 1.00 (0.90–1.12)<br>P = 0.938 | 1.03 (1.00–1.06)<br>P = 0.098 | 0.86 (0.65–1.14)<br>P = 0.291 | 1.03 (0.96–1.12)<br>P = 0.401 | 1.46 (0.96–2.24)<br>P = 0.078 | 1.34 (1.26–1.42)<br>P < 0.001 | 1.36 (1.21–1.54)<br>P < 0.001 |
| **Children aged ≤18 years** | | | | | | | | |
| SARS-CoV-2<br>(N = 192) | 0.96 (0.85–1.09)<br>P = 0.556 | 1.22 (0.99–1.51)<br>P = 0.063 | 0.95 (0.89–1.01)<br>P = 0.113 | 2.91 (1.88–4.49)<br>P < 0.001 | 0.97 (0.83–1.14)<br>P = 0.713 | 0.70 (0.32–1.54)<br>P = 0.373 | — | — |
| Influenza A<br>(N = 192) | 0.88 (0.74–1.04)<br>P = 0.137 | 0.67 (0.47–0.97)<br>P = 0.034 | 0.99 (0.88–1.12)<br>P = 0.867 | 0.88 (0.45–1.73)<br>P = 0.711 | 0.80 (0.63–1.00)<br>P = 0.053 | 2.13 (0.76–5.99)<br>P = 0.151 | — | — |
| RSV<br>(N = 192) | 1.07 (0.90–1.27)<br>P = 0.463 | 0.82 (0.58–1.16)<br>P = 0.256 | 1.02 (0.93–1.12)<br>P = 0.658 | 1.16 (0.59–2.28)<br>P = 0.670 | 0.68 (0.50–0.92)<br>P = 0.013 | 0.71 (0.26–1.91)<br>P = 0.492 | — | — |
| RV/EV<br>(N = 192) | 1.06 (1.02–1.10)<br>P = 0.002 | 1.05 (0.97–1.13)<br>P = 0.234 | 1.00 (0.98–1.02)<br>P = 0.949 | 1.03 (0.91–1.17)<br>P = 0.659 | 1.03 (0.99–1.08)<br>P = 0.153 | 1.47 (1.18–1.83)<br>P < 0.001 | — | — |
| **Coinfection among syndromic panels from children aged ≤5 years** | | | | | | | | |
| Coinfection<br>(N = 192) | 0.93 (0.89–0.98)<br>P = 0.005 | 1.01 (0.90–1.12)<br>P = 0.903 | 1.02 (1.00–1.05)<br>P = 0.069 | 1.01 (0.83–1.22)<br>P = 0.951 | 1.03 (0.95–1.11)<br>P = 0.486 | 1.37 (0.92–2.04)<br>P = 0.123 | — | — |

Negative binomial (NB2) models of monthly detections with the log number of tests reporting each target as an offset, site and calendar-month fixed effects and panel Newey–West standard errors (lag of 3 months); all predictors were in the same model. Panel share and age ≤5 share were included only in coinfection models among all multiplex tests. Season-year effects are respiratory seasons (July to June). N, site-months. P values are not adjusted for multiple comparisons.

### TABLE S3. First day of instruction by school district and school year

| Site | School district | 2022–23 | 2023–24 | 2024–25 | 2025–26 |
| --- | --- | --- | --- | --- | --- |
| TAMC | Hawaii State Department of Education | Aug 1, 2022‡ | Aug 7, 2023 | Aug 5, 2024 | Aug 4, 2025 |
| BAMC | Fort Sam Houston ISD | Aug 15, 2022 | Aug 14, 2023 | Aug 14, 2024 | Aug 13, 2025 |
| WAMC | DoDEA Fort Bragg schools | Aug 22, 2022 | Aug 21, 2023 | Aug 19, 2024 | Aug 18, 2025 |
| WAMC | Cumberland County Schools | Aug 29, 2022§ | Aug 28, 2023‡ | Aug 26, 2024† | Aug 25, 2025‡ |
| MAMC | Clover Park School District | Aug 31, 2022 | Aug 30, 2023 | Aug 28, 2024 | Aug 27, 2025 |

Historical first and last days and major breaks were used for each district-year, with standard single-day holidays added by rule. ‡, complete published calendar. †, no historical calendar available; extrapolated from the district’s 2026–27 calendar. §, documented first day; other dates extrapolated from the district’s 2026–27 calendar. WAMC values were the mean of DoDEA Fort Bragg schools and Cumberland County Schools.

**FIG S1.** Pearson correlation of monthly positivity between each pair of sites for SARS-CoV-2, influenza A, RSV, RV/EV and human metapneumovirus, March 2022–February 2026. All panels share one color scale; diagonal cells (each site with itself) are blank.

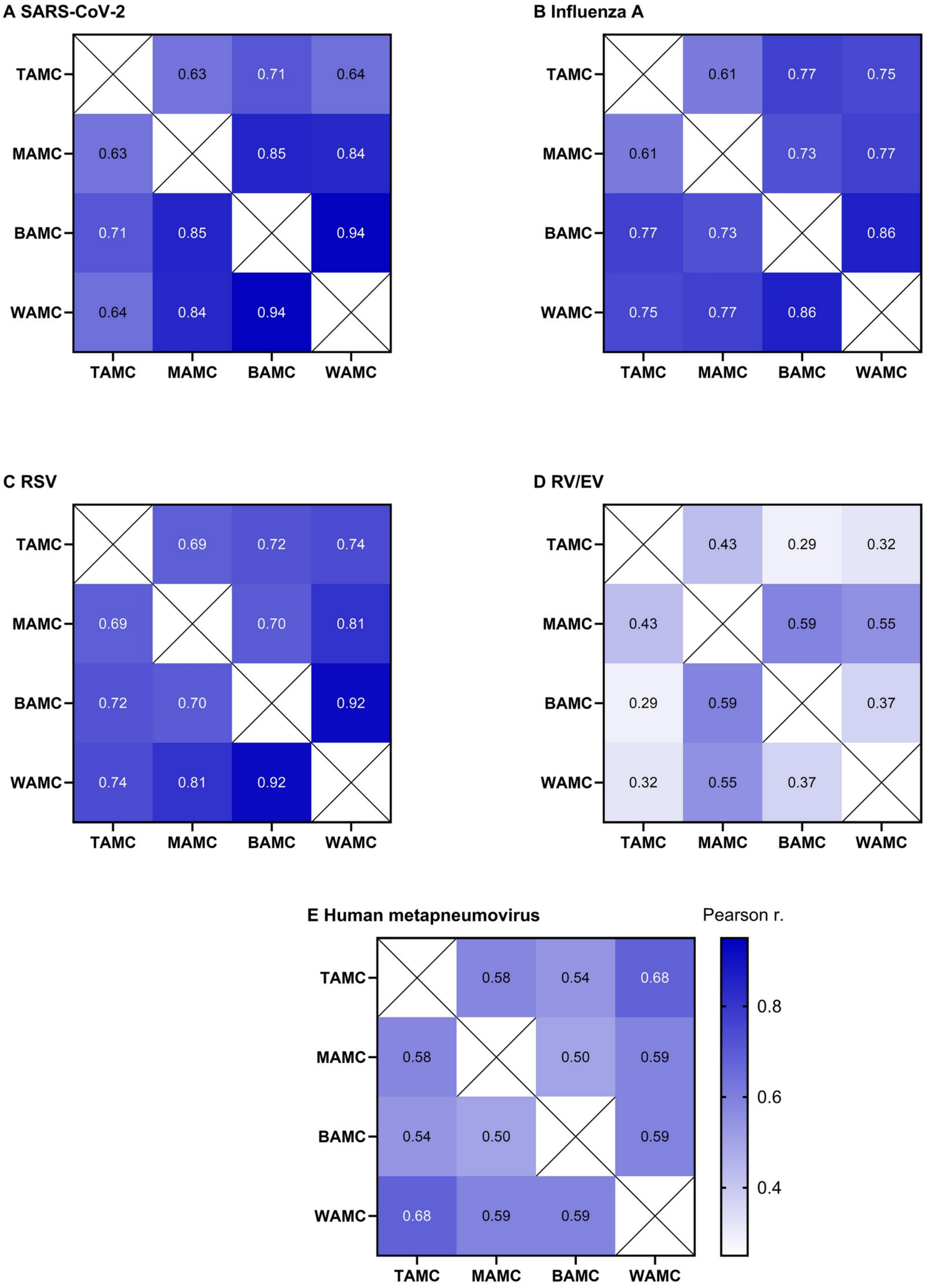

**FIG S2.** Coinfections. (A) Monthly percentage of syndromic panels from children aged ≤5 years with two or more organisms detected, all sites pooled. (B) Percentage of coinfections that included RSV, influenza A, SARS-CoV-2, RV/EV, adenovirus or human metapneumovirus, by calendar month (all ages and sites). (C) The 10 most common combinations, by assay.

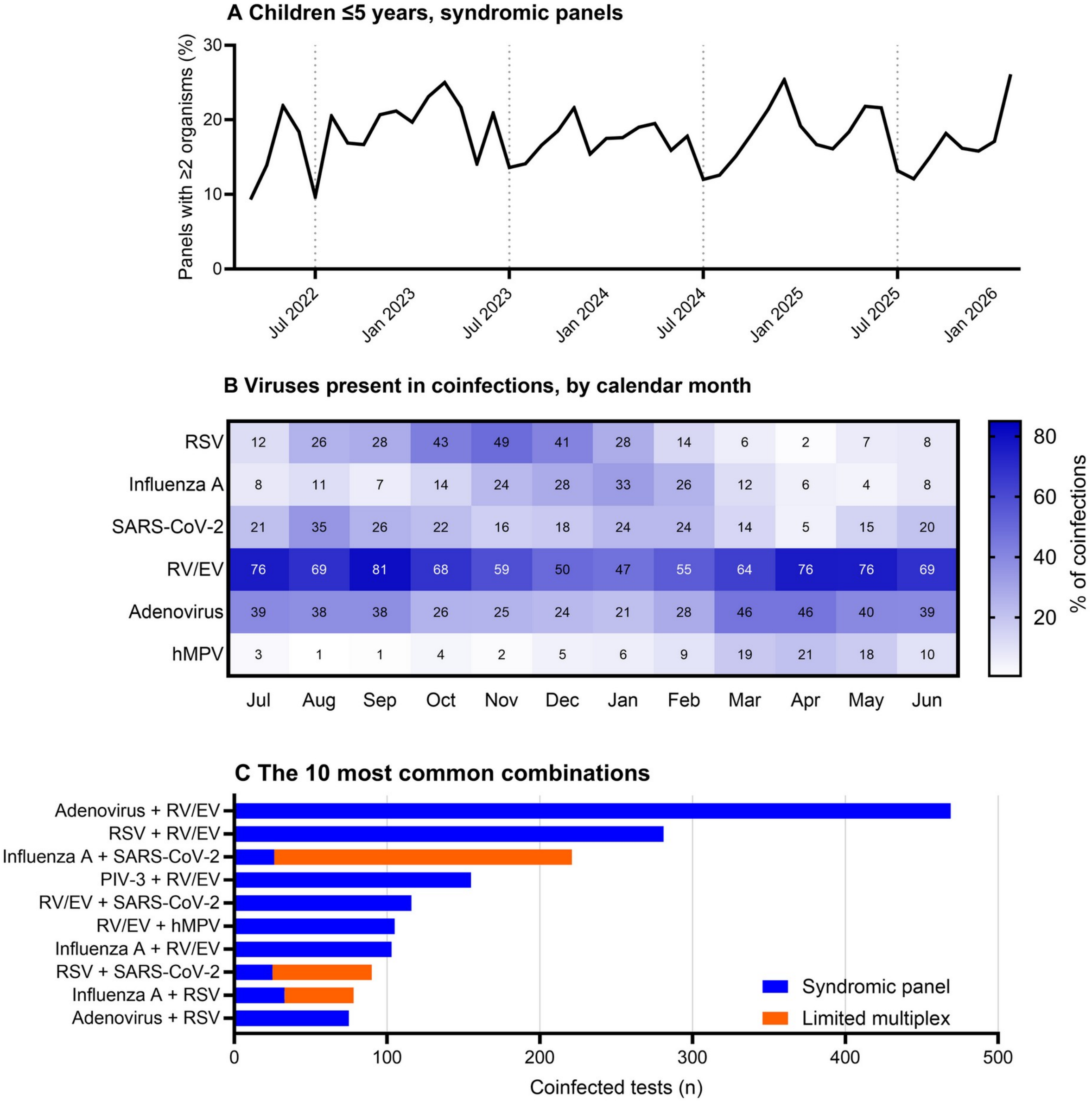

**FIG S3.** RV/EV positivity after the start of the school year, by site. Rate ratios (95% CIs) for August, September and October relative to July, with the four study years pooled, from negative binomial models with log tests as an offset and year fixed effects, with heteroskedasticity-robust standard errors. Open diamonds, all sites pooled. Legend dates give the range of first days of instruction across school years (Table S3).

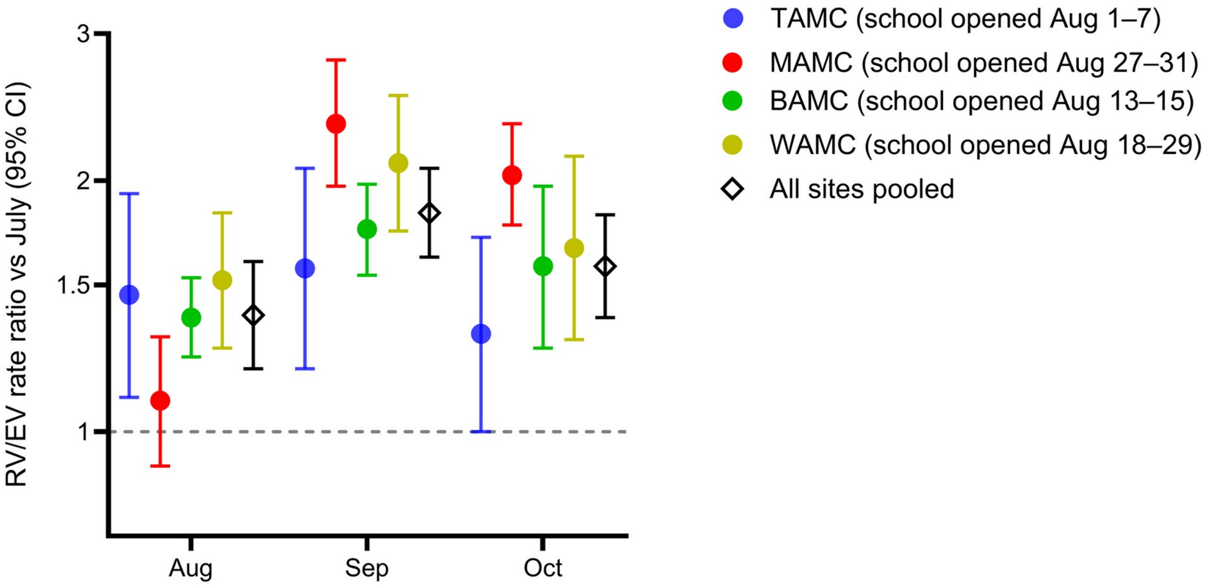
